# Statin Usage is Associated with Acceleration in Kidney Function Decline in Autosomal Dominant Tubulointerstitial Kidney Disease-*MUC1*

**DOI:** 10.64898/2026.12.01.26369406

**Authors:** Noah S. Couch, Kendrah O. Kidd, Claudia Izzi, Holly Mabillard, Becky Mingyao Ma, João Paulo Oliveira, Judy Savige, C. John Sperati, Nikola Zagorec, Silvie Rajnochová-Bloudíčková, Ondřej Viklický, Edgar Hibbins, Andrea Guerin, Andrew Yanik, Paul J. Phelan, Anna S. Li, Kate Hillman, Lauren Martin, Abbigail Taylor, Sharianna Vargas, Stephanie Cloud, Antonio Sanchez, Alice Porto Vasconcelos, Diego Toso, Federico Alberici, Colm Rowan, Michelle Clince, Yvonne Thoß, Pedro Lisboa-Gonçalves, Aditi Agarwal, Amy Sussman, Roser Torra, Adria Tinoco, Monica Furlano, Weiwen Guo, Hussain Abde Ali Karimi, Isabel Tavares, Per Morten Knappskog, Ognjen Bojovic, Michael Wiesener, John A. Sayer., Peter Conlon, Martina Živná, Stanislav Kmoch, Anthony J. Bleyer

**Affiliations:** Section on Nephrology, Wake Forest University School of Medicine, Winston-Salem, NC, USA; Research Unit for Rare Diseases, Department of Pediatrics and Inherited Metabolic Disorders, First Faculty of Medicine, Charles University, Prague, Czech Republic; Clinical Genetics Unit, ASST Spedali Civili of Brescia, Brescia (Italy); Department of Molecular and Translational Medicine, University of Brescia, Brescia Italy; Biosciences Institute, Faculty of Medical Sciences, Newcastle University, Central Parkway, Newcastle upon Tyne, U.K.; Renal Services, Newcastle upon Tyne Hospitals NHS Foundation Trust, Newcastle upon Tyne, U.K.; Division of Nephrology, Department of Medicine, Queen Mary Hospital, School of Clinical Medicine, Li Ka Shing Faculty of Medicine, The University of Hong Kong, Hong Kong Special Administrative Region, China; Service of Human Genetics, São João University Hospital, Porto, Portugal; University of Melbourne, Parkville VIC 3050, Australia; Royal Melbourne Hospital, Parkville VIC 3050, Australia; Division of Nephrology, Johns Hopkins University School of Medicine, Baltimore, MD; School of Medicine, University of Zagreb, Croatia & Department of Nephrology and Dialysis, Dubrava University Hospital, Zagreb, Croatia; Department of Nephrology, Transplant Centre, Institute for Clinical and Experimental Medicine, Vídeňská 1958, Prague 14021, Czech Republic; NIHR Newcastle Biomedical Research Centre, Newcastle upon Tyne, UK; of Medical Genetics, Dept of Pediatrics, Queen’s University, Kingston ON Canada; Dartmouth Hitchcock Medical Center, Lebanon, NH, USA; Royal Infirmary of Edinburgh, Edinburgh, UK; Manchester Cell-Matrix Centre, Division of Cell-Matrix Biology and Regenerative Medicine, School of Biological Sciences, Faculty of Biology, Medicine and Health, University of Manchester, Oxford Road, Manchester, M13 9PL, UK; Manchester University NHS Foundation Trust, Manchester Royal Infirmary, Oxford Road, Manchester, M13 9WL, UK; Service of Human Genetics, São João University Hospital, Porto, Portugal; Service of Human Genetics, Department of Pathology, Faculty of Medicine of the University of Porto, Porto, Portugal; Nephrology and Dialysis Department, ERKNet reference centre, ASST Spedali Civili of Brescia, Brescia, Italy; Nephrology Unit, ASST Spedali Civili of Brescia, Brescia, Italy; Department of Medical and Surgical Specialties, Radiological Sciences and Public Health, University of Brescia, Brescia, Italy; Department of Nephrology, Beaumont Hospital, Beaumont Road, Dublin, Ireland; Dept. Nephrology and Hypertension, University Hospital Erlangen, Friedrich-Alexander University Erlangen-Nürnberg, Erlangen, Germany; Department of Nephrology, Hospital Universitário São João, Porto, Portugal; Department of Medicine, Faculdade Medicina Universidade Porto, Porto, Portugal; RiSE-Health, Porto, Portugal; Newcastle University, Newcastle upon Tyne, United Kingdom; Division of Nephrology, Department of Medicine, University of Arizona Health Sciences Center, AZ, USA; Department of Nephrology, Inherited Kidney Diseases, Fundació Puigvert, IR Sant Pau, RICORS2040 Renal, ERKNet Reference Centre, Universitat Autónoma de Barcelona, Spain; Sengkang General Hospital, Singapore; Renal Electrolyte, Department of Medicine, University of Pittsburgh Medical Center (UPMC), Pittsburgh, Pennsylvania, USA; Service of Nephrology, São João University Hospital, Porto, Portugal; Department of Medical Genetics - Haukeland University Hospital, Bergen, Norway; Department of Clinical Science, University of Bergen, Bergen, Norway

**Keywords:** Autosomal dominant tubulointerstitial kidney disease, ADTKD, *MUC1*, *UMOD*, mevalonate, statin, prenylation

## Abstract

**Background:** In autosomal dominant tubulointerstitial kidney disease (ADTKD) caused by pathogenic variants in *MUC1*, a mutant mucin-1 protein is created that deposits within the endoplasmic reticulum Golgi intermediate compartment of distal tubular cells of the kidneys, generating an unfolded protein response (UPR). Prenylation of these unfolded proteins assists in their degradation. Statin therapy inhibits the mevalonate pathway and decreases protein prenylation, leading to an increase in mutant MUC1 accumulation. In a retrospective study of ADTKD-*MUC1* Cypriot patients, statins adversely affected the rate of estimated glomerular filtration rate (eGFR) decline. The purpose of this retrospective study was to confirm findings of an adverse effect of statins on eGFR in ADTKD-*MUC1* patients and to determine if statins adversely affect eGFR decline in ADTKD-*UMOD* patients.

**Methods:** We obtained clinical and laboratory data before and after the initiation of statin therapy in 23 ADTKD-*MUC1* and 35 ADTKD-*UMOD* patients. We matched these patients to 107 patients who were not prescribed statin therapy.

**Results:** In ADTKD-*MUC1* patients with pre- and post-statin eGFR values (N=23), the mean eGFR slope pre-statin was –2.11 (−2.82, −1.40) and post-statin was –3.90 (−4.81 to –3.00) mL/min/1.73 m^2^/year, with a statistically significant change in eGFR decline of −1.80 (−2.76, −0.84) mL/min/1.73 m^2^ /year (p<0.001). 19 of 23 (83%) ADTKD-*MUC1* patients had an increased eGFR decline post-statin vs pre-statin usage, compared to 18 of 35 (51%) ADTKD-*UMOD* patients (p=0.016). In ADTKD-*UMOD* patients (N=35), the mean eGFR slope pre-statin was −1.80 (−2.40, −1.19) and post-statin −2.07 (−2.74, −1.41) mL/min/1.73 m^2^/year, which was not significantly different (p=0.467).

**Conclusions:** In this retrospective study, ADTKD-*MUC1* patients prescribed statins experience an accelerated decline in kidney function, confirming prior findings. There was not a significant change in eGFR decline in ADTKD-*UMOD* patients starting statins. ADTKD-*MUC1* patients and their physicians should be aware of the potential adverse effect of statins on eGFR decline.

## Introduction

[This manuscript has been published in pre-print form to rapidly alert patients and healthcare providers of the recently identified potential hazard of statin usage in patients with ADTKD-*MUC1*. We continue to collect cases of lipid-lowering medication usage in ADTKD and appreciate any referrals in this regard (contact.)]

Autosomal dominant tubulointerstitial kidney disease (ADTKD) is caused by pathogenic variants in the *UMOD*^1^, *MUC1*^2^,*REN*^3^, and APOA4^4^ genes. Clinical manifestations include autosomal dominant inheritance, a bland urinary sediment and progressive chronic kidney disease (CKD), with kidney failure (KF) requiring dialysis or kidney transplantation developing between 20 and 80 years.^5^ The genetic causes of ADTKD are included in most inherited kidney disease gene panels except for MUC1, due to technical difficulties in sequencing of the MUC1 gene.^6^ Patients with ADTKD who have a negative inherited kidney disease gene panel and a family history of ADTKD should undergo freely available ADTKD-*MUC1* testing (see www.rikd.org/resources) but are often not referred and remain undiagnosed. Recent computational advances^7^ are now allowing for identification of MUC1 pathogenic variants using data from whole exome sequencing.

ADTKD-*MUC1* and ADTKD-*UMOD* are caused by the deposition of their respective mutated proteins in the endoplasmic reticulum Golgi intermediate compartment (ERGIC).^8,9^ Brown and colleagues presented an abstract at the American Society of Nephrology Kidney Week 2026 regarding prenylation in ADTKD-*MUC1*.^10^ Using spatial proteomics, they identified prenylation as an important step in the degradation of mutant mucin-1. Protein prenylation^11–13^ is a post-translational modification that covalently attaches geranylgeranyl pyrophosphate (GGPP), a 20-carbon isoprenoid lipid, or farnesyl pyrophosphate (FPP), a 15-carbon isoprenoid lipid, to a protein. GGPP and FPP are generated through the mevalonate pathway. Prenylation enables proteins to bind to cell membranes, mediating protein-protein interactions and cellular signaling, which includes initiating the unfolded protein response. When the mevalonate pathway is inhibited, cellular functions dependent upon prenylation are affected. In ADTKD-*MUC1*, the prenylation pathway is up-regulated and facilitates removal of mutant MUC1 from the cell.^10^ Prenylation in ADTKD-*MUC1* may be inhibited when the mevalonate pathway is inhibited by statins, decreasing the conversion of hydroxy-3-methylglutaryl-CoA (HMG-CoA) to mevalonate and decreasing the production of cellular GGPP and FPP, thereby reducing protein prenylation. Observations in cellular and mouse models of ADTKD-*MUC1* showed that reduction in prenylation led to accumulation of mutant mucin-1, increasing cellular toxicity.^10^ This finding translated to patient outcomes in a cohort of Cypriot ADTKD-*MUC1* patients followed by Papagregoriou, who had an accelerated rate of decline in estimated glomerular filtration rate (eGFR) after statin initiation.^10^

Statins are medications often used as a first-line therapy to lower low density lipoprotein (LDL) cholesterol and are associated with a decrease in cardiac mortality in the general population. The American College of Cardiology and American Heart Association recommend LDL-lowering therapy for primary prevention in adults aged 40 to 75 years with CKD stages 3-4, independent of LDL cholesterol value.^14^ Meta-analyses of statin usage in CKD patients have shown a reduction in all-cause mortality.^15,16^

The purpose of this investigation was to perform a retrospective study to determine if there was an accelerated eGFR decline in patients with ADTKD-*MUC1* or ADTKD-*UMOD* who were receiving statins.

## Methods

The study was approved by the Wake Forest University Health Sciences Institutional Review Board (WFUHS IRB00158233).

### Patient selection

We identified patients taking statins from the Wake Forest Observational Prospective Trial in Modeling UMOD and MUC1 (OPTIMUM) cohort study of 220 individuals with ADTKD and patients in the Wake Forest-Charles University ADTKD registry who had previously reported statin usage (see flow diagram in Figure 1). We also emailed all registry participants and asked them to contact us if they had taken statins prior to kidney failure. We emailed all healthcare providers for whom we provided MUC1 genetic testing and investigators interested in ADTKD. Control patients were chosen from participants in the Wake Forest-Charles University ADTKD Registry (see below).

**Figure 1.**
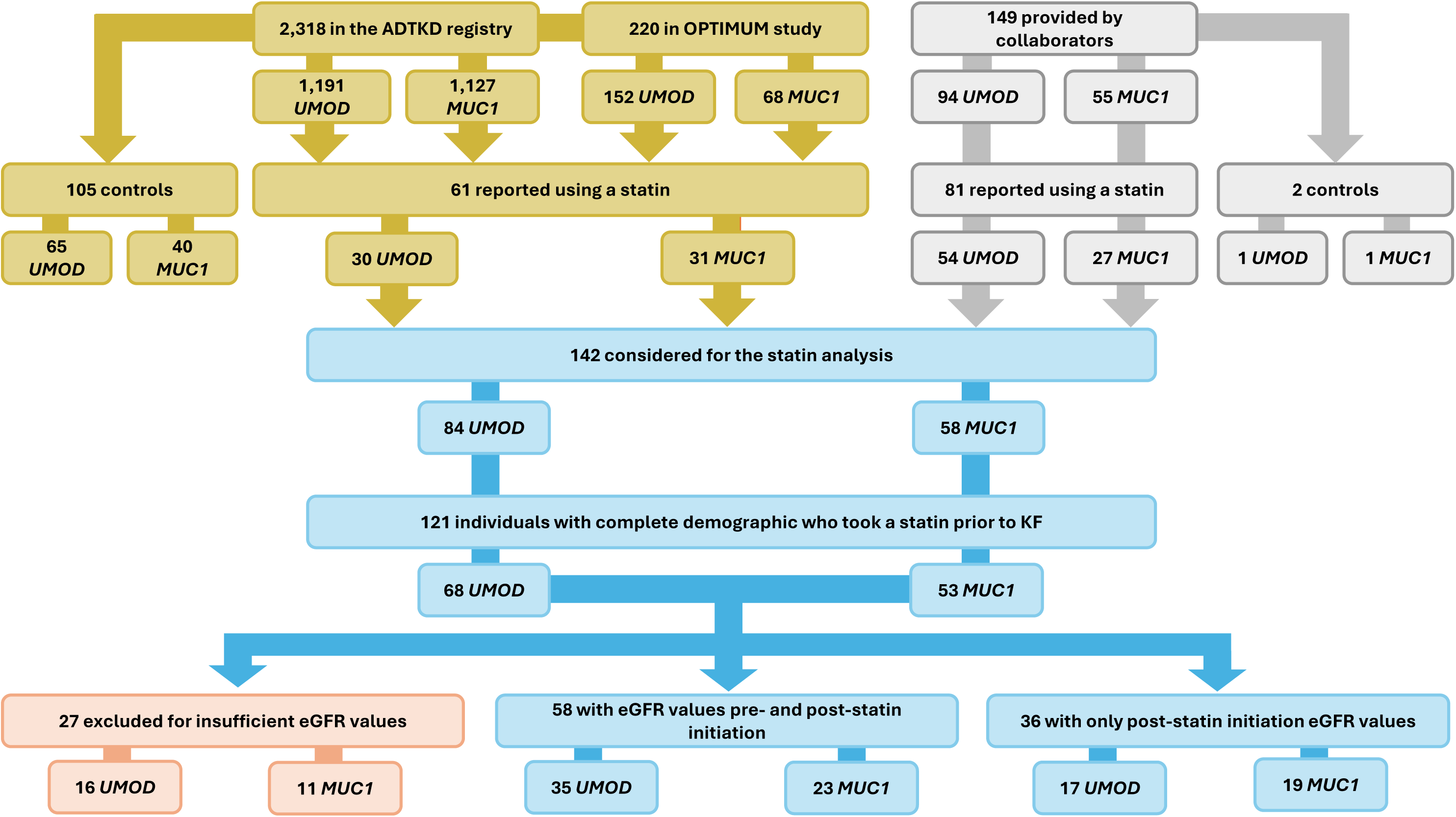
Flow diagram for the study. The Optimum Study (Observational Prospective Study in Modeling UMOD and MUC1) is a prospective study of patients with ADTKD-*UMOD* and ADTKD-*MUC1*. The ADTKD registry is the Wake Forest-Charles University Autosomal Dominant Tubulointerstitial Kidney Disease registry.

### Study Design

We conducted a retrospective study of statin usage in patients with ADTKD-*UMOD* or ADTKD-*MUC1*. The following data were collected using the REDCap^17^ data system (see Supplementary Material S1 for data collection form): de-identified demographic data, ADTKD disease type, eGFR values and respective dates prior to, during, and after statin usage, use of other cholesterol-lowering medications, use of sodium glucose transporter-2 (SGLT-2) inhibitors and glucagon-like peptide-1 (GLP-1) agonists, indications for statin initiation, and lipid profiles prior to statin usage.

We compared the rate of disease progression between statin users and matched controls. As a surrogate for disease progression, we used eGFR, calculated with the more accurate 2009 CKD-EPI equation.^18^

We examined the following hypotheses that were generated prior to data collection and analysis:

1. The rate of eGFR decline was different before and after starting statins in ADTKD-*MUC1* patients (tested by comparing the pre-start and post-start slopes).
2. The rate of eGFR decline was different before and after starting statins in ADTKD-*UMOD* patients (tested by comparing the pre-start and post-start slopes).

Patients included in the analysis met the following criteria: (1) Genetically confirmed ADTKD-*UMOD* or ADTKD-*MUC1*, (2) Reported statin usage prior to transplant or dialysis initiation. (3) Patients were required to have at least two eGFR measurements, at least three months apart, before and after statin initiation. Patients with post-statin eGFR values but no pre-statin values were analyzed as a separate group. Statin start was defined as the first date the patient was known to be on a statin and was considered time zero for that patient’s timeline (see Figure 2). If the statin start date could not be confirmed, we identified the latest date that the patient was definitively not receiving statins and the earliest date that the patient was definitively receiving statins as time zero. The coordinators collecting data were blinded to the rate of eGFR decline. Statin dosages were grouped into low-, medium-, and high-intensity statins as per American Heart Association guidelines.^14^

**Figure 2:**
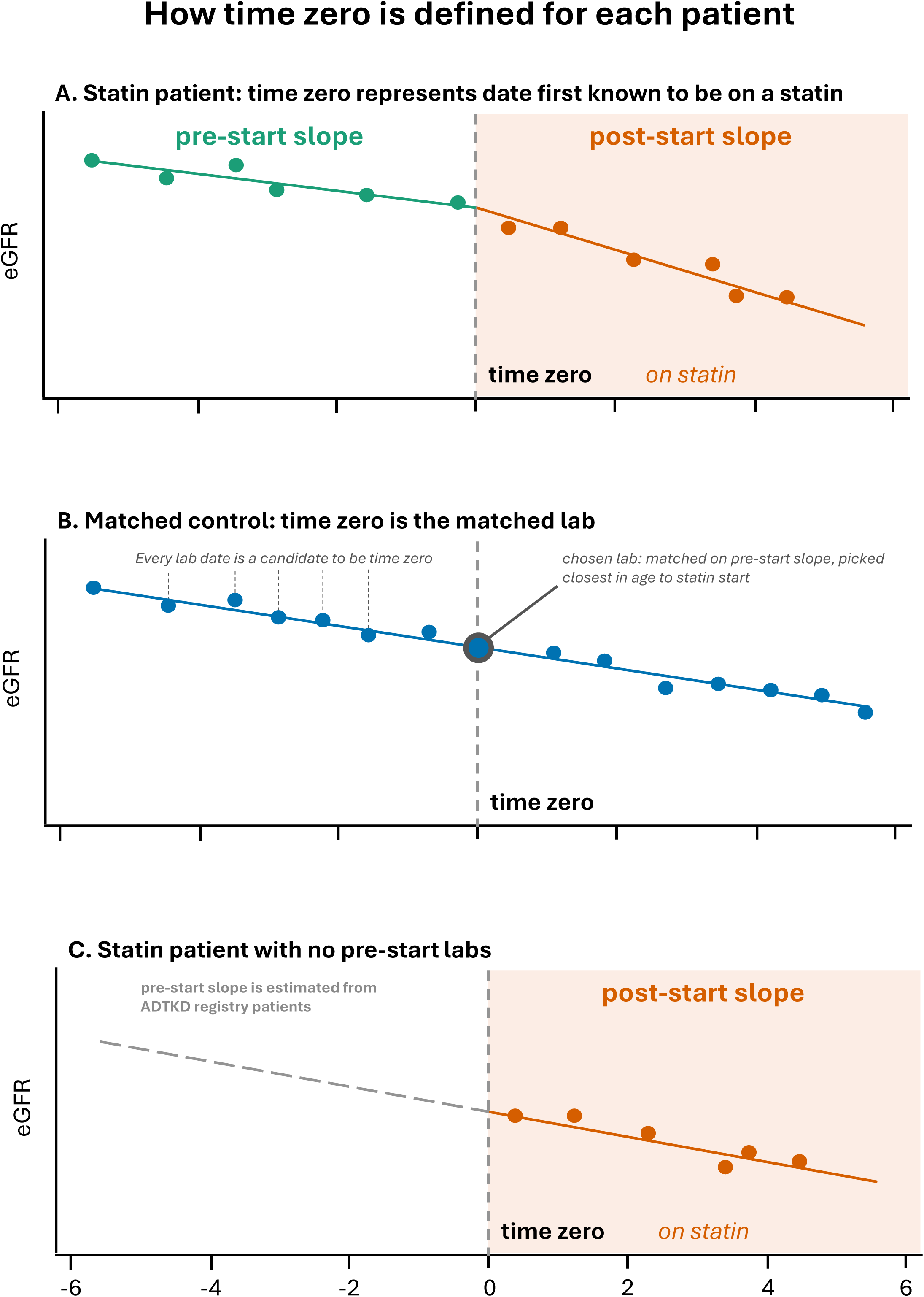
Time zero determination for different groups in the study. (A) For patients with pre- and post-statin eGFR data, time zero was the date the patient was first known to be taking a statin. (B). Controls were patients with at least five eGFR measurements. After matching for ADTKD disease type and sex, controls were matched as closely as possible to the eGFR and age for the cases at the time of statin initiation (see Methods). The control data point that was closest to age and eGFR at statin initiation for cases was considered time zero, with subsequent data points post-time zero. (C) For patients in whom eGFR data was only available post-statin usage, time zero was the date of statin initiation. The pre-statin initiation eGFR decline slope was estimated by modeling the eGFR decline of similar patients (same ADTKD subtype and sex) based on eGFR and age (see Methods).

Controls were patients who had not received statins. For these patients, we determined a time zero that corresponded to a start date for statin usage in the cases (see Figure 2). We then compared eGFR decline before and after time zero for controls with eGFR decline before and after statin initiation in cases. Controls were identified with risk-set matching, in which each case (patient treated with statins) is compared with controls who have a similar history up to the same point in time.^19,20,21^

### Matching

Each individual in the statin group was matched with up to two unrelated control patients. Matching was exact on disease type and sex. Within those, each eGFR measurement of a potential control was treated as a candidate for timepoint zero, corresponding to the start date for statins in the cases. Timepoint zero met the following criteria:

- At least two eGFR measurements before and after the timepoint, with at least one year of follow-up on each side.
- Age at the candidate visit was within ten years of the statin patient’s age when first known to be on a statin.
- Average eGFR decline was within 1 mL/min/1.73 m^2^/year of the statin patient’s average decline before statin start.
- When several candidate visits were eligible for the same statin patient, the visit closest in age to statin initiation was chosen. Controls were then assigned without replacement. Statin patients with the fewest eligible controls were matched first. Once each statin patient was matched with a control, a second round of matching added another control where one was eligible. Time zero for cases was the date of statin initiation, and time zero for controls was determined as above. Figure 2 displays how time zero was defined for each patient group.

## Statistical Analysis

Descriptive statistics were calculated for all demographic variables and reported as median (first quartile, third quartile) for continuous variables and number (percent) for categorical variables. The average pre-time zero eGFR decline was calculated by a patient-level ordinary least squares regression model with time to time zero as the covariate. Note that these values will differ from the pre-start slope estimates in the full model described below. The slope coefficient was reported as the mean annual change in eGFR, with negative slopes indicating loss of eGFR over time. Ordinary least squares regression was also used to calculate estimates of eGFR slopes post-statin initiation. The number of patients whose post-time zero slope was steeper than their pre-time zero slope is compared using an uncorrected Pearson’s chi-square test.

We modeled eGFR with a piecewise linear mixed-effects model with a change point at time zero.^22^ For each disease type and study group, we estimated the pre- and post-time zero slopes, as well as the difference in slopes as a linear combination of fixed effects (see Supplementary Methods for model definition and diagnostics). The primary estimand was the difference in post-start slopes between the statin and control groups. This was estimated separately for ADTKD-*UMOD* and ADTKD-*MUC1* groups. Unadjusted two-sided 95% confidence intervals and p-values are presented alongside these estimates, with standard errors from the restricted maximum likelihood (REML) fit and degrees of freedom from the Satterthwaite approximation^23^as implemented in the lmerTest R package.^24^

A priori, we recognized a selection bias if we included only patients who had both pre- and post-statin eGFR usage. We postulated that patients who did not have pre-statin data had been on statins for a longer period of time, had a slower rate of eGFR decline while on statins, and likely had a slower rate of eGFR decline prior to statin usage. To assess if patients without eGFR data prior to statin usage had milder disease, we fit a linear model with the outcome being the first eGFR value on statins with time and patient group (patients with pre-statin eGFR values vs. patients without pre-statin eGFR values) as covariates.

To estimate whether eGFR slope changed after statin usage in patients without eGFR values prior to statin usage, we needed to estimate eGFR decline in patients without eGFR values prior to statin usage. Using data from the ADTKD registry on patients with at least five continuous years of eGFR measurements (at least five labs), we created a model stratified by sex and disease type with the outcome variable eGFR decline in the prior three years and independent variables age and eGFR. For patients without a baseline eGFR while on statins, we then imputed a baseline eGFR using this model and the patient’s eGFR and age.

For patients stopping statin usage, we report the last eGFR value before stopping and the most recent eGFR value after stopping.

The analysis was run in R version 4.3.3.^25^ Both the primary piecewise linear mixed effects model and supplementary mixed effects model were fit using the lme4 package.^26^ The lmerTest package was also used to calculate the models’ confidence intervals and p-values.^24^ The tidyverse package was also used in the analysis.^27^

## Results

Figure 1 provides a flow diagram. There were 23 ADTKD-*MUC1* and 35 ADTKD-*UMOD* patients who had pre- and post-statin eGFR values. There were 19 ADTKD-*MUC1* and 17 ADTKD-*UMOD* patients who had eGFR values only after statin initiation (see Supplementary Figure S2 for patient-level follow-up in both analysis groups). Table 1 shows characteristics of the four groups and controls. The primary indication for statin usage was an abnormal lipid profile in 62% of ADTKD-*MUC1* patients. ADTKD-*MUC1* and ADTKD-*UMOD* statin users were similar prior to statin usage. 70% of ADTKD-*MUC1* patients with pre- and post-eGFR data were on moderate intensity statins vs. 80% of ADTKD-*UMOD* patients, precluding comparisons of statin intensity (see Supplementary Methods for definitions on the intensity of statin medications). Ezetimibe use was present in only four (17%) of ADTKD-*MUC1* patients.

**Table 1.** Basic demographics and baseline values by study group. For continuous values, values in parentheses indicate the first and third quartiles.

|  | **ADTKD-*MUC1*** |  |  | **ADTKD-*UMOD*** |  |  |
|  | **Statin group with pre- and post statin eGFR values**<br>N = 23<sup>*1*</sup> | **Statin group without pre-statin eGFR values**<br>N = 19<sup>*1*</sup> | **Controls**<br>N = 41<sup>*1*</sup> | **Statin group with pre- and post statin eGFR values**<br>N = 35<sup>*1*</sup> | **Statin group without pre-statin eGFR values**<br>N = 17<sup>*1*</sup> | **Controls**<br>N = 66<sup>*1*</sup> |
|---|---|---|---|---|---|---|
| **Demographics** |  |  |  |  |  |  |
| **Age (years)** | 61 (52, 68) | 67 (63, 73) | 60 (50, 68) | 63 (53, 72) | 63 (57, 71) | 64 (52, 69) |
| **Gender** |  |  |  |  |  |  |
| Female | 12 (52%) | 10 (53%) | 23 (56%) | 18 (51%) | 9 (53%) | 32 (48%) |
| Male | 11 (48%) | 9 (47%) | 18 (44%) | 17 (49%) | 8 (47%) | 34 (52%) |
| **Race** |  |  |  |  |  |  |
| American Indian | 0 (0%) | 0 (0%) | 2 (5%) | 0 (0%) | 0 (0%) | 0 (0%) |
| Asian or Pacific Islander | 1 (4%) | 0 (0%) | 0 (0%) | 1 (3%) | 0 (0%) | 1 (2%) |
| Black or African American | 0 (0%) | 1 (5%) | 2 (5%) | 0 (0%) | 0 (0%) | 1 (2%) |
| White | 22 (96%) | 18 (95%) | 37 (90%) | 34 (97%) | 17 (100%) | 64 (97%) |
| **History of Smoking** | 4 (27%)<br>(8 unknown) | 5 (45%)<br>(8 unknown) | 13 (33%)<br>(2 unknown) | 4 (29%)<br>(21 unknown) | 3 (43%)<br>(10 unknown) | 18 (28%)<br>(1 unknown) |
| **Patients subsequently developing kidney failure (%)** | 12 (52%) | 7 (37%) | 18 (44%) | 11 (31%) | 6 (35%) | 23 (35%) |
| **Age at Kidney Failure** | 53 (44, 60) | 65 (58, 70) | 54 (47, 65) | 67 (62, 73) | 64 (52, 70) | 56 (52, 62) |
| **Statin Information** |  |  |  |  |  |  |
| **Total Cholesterol before start<sup>*2*</sup> (mg/dL)** | 212 (170, 265) | 269 (204, 286) | 200 (165, 238) | 206 (189, 240) | 252 (211, 256) | 210 (171, 241) |
| **LDL before start<sup>*2*</sup> (mg/dL)** | 135 (89, 162) | 155 (128, 183) | 120 (100, 139) | 132 (107, 157) | 127 (103, 169) | 146 (113, 147) |
| **HDL before start<sup>*2*</sup> (mg/dL)** | 61 (55, 63) | 55 (43, 70) | 45 (42, 72) | 48 (43, 62) | 42 (38, 48) | 44 (40, 55) |
| **Triglycerides before start<sup>*2*</sup> (mg/dL)** | 103 (64, 170) | 130 (103, 208) | 108 (95, 148) | 122 (73, 156) | 234 (153, 275) | 113 (95, 234) |
| **Indication** |  |  |  |  |  |  |
| High cholesterol | 16 (70%) | 10 (53%) | — | 20 (57%) | 10 (59%) | — |
| Kidney health | 4 (17%) | 3 (16%) | — | 2 (6%) | 1 (6%) | — |
| Heart attack | 0 (0%) | 0 (0%) | — | 3 (9%) | 1 (6%) | — |
| Stroke | 0 (0%) | 1 (6%) | — | 0 (0%) | 0 (0%) | — |
| After procedure or hospitalization | 0 (0%) | 0 (0%) | — | 1 (3%) | 1 (6%) | — |
| Not reported | 3 (13%) | 5 (26%) | — | 9 (26%) | 4 (24%) | — |
| **Atorvastatin (Lipitor)** | 11 (48%) | 12 (63%) | — | 25 (71%) | 10 (59%) | — |
| **Lovastatin** | 0 (0%) | 0 (0%) | — | 0 (0%) | 1 (6%) | — |
| **Pravastatin** | 2 (9%) | 2 (11%) | — | 2 (6%) | 1 (6%) | — |
| **Rosuvastatin (Crestor)** | 5 (22%) | 2 (11%) | — | 5 (14%) | 3 (18%) | — |
| **Simvastatin (Zocor, Flolipid)** | 5 (22%) | 4 (21%) | — | 9 (26%) | 5 (29%) | — |
| **Atorvastatin/Ezetimibe combination** | 1 (4%) | 2 (11%) | — | 0 (0%) | 1 (6%) | — |
| **Other** | 2 (9%) | 1 (6%) | — | 0 (0%) | 0 (0%) | — |
| **Statin Intensity (ACC/AHA)** |  |  |  |  |  |  |
| High Intensity | 1 (4%) | 1 (6%) | — | 7 (19%) | 1 (5%) |  |
| Moderate Intensity | 16 (70%) | 14 (82%) | — | 28 (80%) | 13 (68%) |  |
| Low Intensity | 2 (9%) | 2 (12%) | — | 2 (6%) | 2 (11%) |  |
| **Ezetimibe** | 4 (17%) | 1 (6%) | — | 7 (20%) | 0 (0%) | — |
| **Laboratory Information** |  |  |  |  |  |  |
| **Age at start<sup>*2*</sup>** | 50 (42, 61) | 52 (47, 61) | 50 (43, 61) | 55 (46, 63) | 46 (43, 52) | 54 (40, 62) |
| **Number of eGFR values before start<sup>*2*</sup>** | 7 (4, 11) | — | 7 (4, 12) | 5 (4, 9) | — | 8 (6, 19) |
| **Number of eGFR values after start<sup>*2*</sup>** | 6 (4, 11) | 11 (7, 16) | 10 (6, 18) | 7 (4, 14) | 6 (3, 12) | 12 (7, 16) |
| **Years of follow up before start<sup>*2*</sup>** | 6.0 (4.0, 11.0) | — | 4.0 (1.9, 8.8) | 6.0 (3.0, 9.0) | — | 5.4 (2.3, 11.9) |
| **Years of follow up after start<sup>*2*</sup>** | 4.1 (1.5, 8.2) | 11.1 (4.8, 14.4) | 3.8 (2.0, 5.9) | 5.4 (2.4, 9.4) | 10.0 (5.0, 19.0) | 2.8 (1.6, 4.7) |
| **Mean eGFR before start<sup>*2,3*</sup>** | 38 (29, 47) | — | 40 (32, 57) | 41 (30, 48) | — | 32 (25, 47) |
| **Average eGFR decline per year before start<sup>*2*</sup>** | -1.48 (-3.70, -0.92) | — | -2.08 (-4.00, -1.09) | -1.68 (-2.70, -0.84) | — | -1.89 (-3.59, -0.83) |
| **Data source** |  |  |  |  |  |  |
| Australia | 0 (0%) | 0 (0%) | 0 (0%) | 0 (0%) | 1 (6%) | 0 (0%) |
| Belgium | 0 (0%) | 0 (0%) | 0 (0%) | 1 (3%) | 0 (0%) | 0 (0%) |
| China | 1 (4%) | 0 (0%) | 0 (0%) | 0 (0%) | 0 (0%) | 0 (0%) |
| Croatia | 0 (0%) | 1 (6%) | 0 (0%) | 0 (0%) | 0 (0%) | 0 (0%) |
| Germany | 0 (0%) | 2 (11%) | 0 (0%) | 2 (6%) | 2 (13%) | 0 (0%) |
| Ireland | 2 (9%) | 1 (6%) | 0 (0%) | 0 (0%) | 0 (0%) | 0 (0%) |
| Italy | 2 (9%) | 0 (0%) | 0 (0%) | 3 (9%) | 0 (0%) | 1 (2%) |
| Norway | 0 (0%) | 2 (11%) | 0 (0%) | 0 (0%) | 0 (0%) | 0 (0%) |
| Portugal | 1 (4%) | 0 (0%) | 0 (0%) | 3 (9%) | 2 (13%) | 0 (0%) |
| Spain | 0 (0%) | 0 (0%) | 0 (0%) | 2 (6%) | 1 (6%) | 0 (0%) |
| United Kingdom | 1 (4%) | 1 (6%) | 0 (0%) | 9 (26%) | 2 (13%) | 0 (0%) |
| United States | 16 (70%) | 11 (61%) | 41 (100%) | 15 (43%) | 9 (53%) | 65 (98%) |

<sup>*1*</sup> *Median (Q1, Q3); n (%)*
<sup>*2*</sup> *Start is defined as the date a statin was started or the date assigned as a pseudo-starting point for controls*
<sup>***3***</sup> The mean eGFR before start is taken in the 2 years prior for consistency with matching parameter

ADTKD-*MUC1* patients without eGFR values prior to statin usage were older (p=0.010, see Table 2) and eventually reached kidney failure at an older age (p=0.010, see Table 2) than those who had eGFR values prior to statin usage. Patients without eGFR values pre-statin usage had a significantly higher age-adjusted eGFR at time zero than ADTKD-*MUC1* patients with pre- and post-statin eGFR data (p=0.033, see Table 2).

**Table 2.** Comparison of characteristics for the group of patients with pre- and post-statin initiation eGFR values vs. patients who received statins and had no pre-statin eGFR values.

|  | **ADTKD-*MUC1*** |  |  | **ADTKD-*UMOD*** |  |  |
| **Characteristic** | **Statin group with pre- and post statin eGFR values**<br>N = 23<sup>*1*</sup> | **Statin group without pre-statin eGFR values**<br>N = 19<sup>*1*</sup> | **p-value**<sup>*2*</sup> | **Statin group with pre- and post statin eGFR values**<br>N = 35<sup>*1*</sup> | **Statin group without pre-statin eGFR values**<br>N = 17<sup>*1*</sup> | **p-value**<sup>*2*</sup> |
|---|---|---|---|---|---|---|
| Age (years) at latest follow-up | 61 (52, 68) | 67 (63, 73) | 0.010 | 63 (53, 72) | 63 (57, 71) | >0.9 |
| Number who subsequently developed kidney failure | 12 (52%) | 7 (37%) | 0.3 | 11 (31%) | 6 (35%) | 0.8 |
| Age (years) of individuals who subsequently developed kidney failure | 53 (44, 60) | 65 (58, 70) | 0.010 | 67 (62, 73) | 64 (52, 70) | 0.6 |
| Age (years) at time zero | 50 (42, 61) | 52 (47, 61) | 0.4 | 55 (46, 63) | 46 (43, 52) | 0.11 |
| Number of eGFR values post-statin initiation | 6 (4, 11) | 11 (7, 16) | 0.2 | 7 (4, 14) | 6 (3, 12) | 0.6 |
| Years of follow-up post-statin initiation | 4.1 (1.5, 8.2) | 11.1 (4.8, 14.4) | 0.003 | 5 (2, 9) | 10 (5, 19) | 0.023 |
| Age-adjusted eGFR at age 50 (while on statin)<sup>3</sup> | 34.30 (27.01, 41.59) | 46.51 (37.95, 55.08) | 0.033 | 37.71 (32.28, 43.14) | 43.31 (35.44, 51.18) | 0.2 |

<sup>*1*</sup> n (%); Median (Q1, Q3)
<sup>*2*</sup> Fisher’s exact test; Wilcoxon rank sum exact test; Pearson’s Chi-squared test; Wilcoxon rank sum test
<sup>3</sup> eGFR estimated from OLS regression, Mean eGFR (95% CI)

**Table 3.** Estimated slopes from the piecewise linear mixed effects model and imputation method.

| **ADTKD** | **Comparison** | **Pre-start slope** | **Post-start slope** | **Change in slope** |
|---|---|---|---|---|
| ADTKD-*MUC1* | Control | -2.19 (-2.77, -1.61) | -2.60 (-3.24, -1.96) | -0.41 (-1.14, 0.32) |
|  | Statin Group | -2.11 (-2.82, -1.40) | -3.90 (-4.81, -3.00) | **-1.80 (-2.76, -0.84)** |
|  | Difference: Statin - Control | 0.08 (-0.83, 1.00) | **-1.31 (-2.41, -0.20)** | **-1.39 (-2.59, -0.18)** |
|  | No pre-statin data<sup>1</sup> | -1.89 (-2.41, -1.30)<sup>1</sup> | -2.44 (-3.26, -1.62) | — |
| ADTKD-*UMOD* | Control | -1.87 (-2.28, -1.45) | -2.37 (-2.89, -1.84) | -0.50 (-1.06, 0.06) |
|  | Statin Group | -1.80 (-2.40, -1.19) | -2.07 (-2.74, -1.41) | -0.28 (-1.03, 0.48) |
|  | Difference: Statin - Control | 0.07 (-0.67, 0.81) | 0.29 (-0.55, 1.14) | 0.22 (-0.71, 1.16) |
|  | No pre-statin data<sup>1</sup> | -1.74 (-2.02, -1.49)<sup>1</sup> | -1.26 (-2.14, -0.37) | — |
| Difference in ADTKD-*MUC1* and ADTKD-*UMOD* | Difference: Statin - Control | — | **-1.60 (-2.99, -0.21)** | — |

<sup>1</sup> Imputed pre-start slope with bootstrap confidence interval

For ADTKD-*MUC1* patients with pre- and post-statin eGFR values, the mean eGFR decline pre-statin initiation was −2.11 (−2.82, −1.40) ml/min/1.73m^2^/year and post-statin initiation was −3.90 (−4.81, −3.00) ml/min/1.73m^2^/year, with a statistically significant difference of −1.80 (−2.76, −0.84) ml/min/1.73m^2^/year (p<0.001). In ADTKD-*MUC1* controls, the slope after assigned time zero was −2.60 (−3.24, −1.96) ml/min/1.73m^2^/year, which was significantly lower in magnitude than the ADTKD-*MUC1* patients after statin initiation with a difference of −1.31 (−2.41, −0.20) ml/min/1.73m^2^/year (p=0.021). Figure 3 shows eGFR decline pre- and post-statin initiation, demonstrating the more rapid loss of eGFR after statin initiation in ADTKD-*MUC1* patients. Figures 4 and 5 show eGFR decline pre- and post-time zero for individual patients. 19/23 (83%) ADTKD-*MUC1* individuals showed worsening eGFR decline post-statin initiation vs. 18/35 (51%) individuals with ADTKD-*UMOD* (p=0.016) and 24/41 (59%) ADTKD-*MUC1* controls (p=0.049).

**Figure 3.**
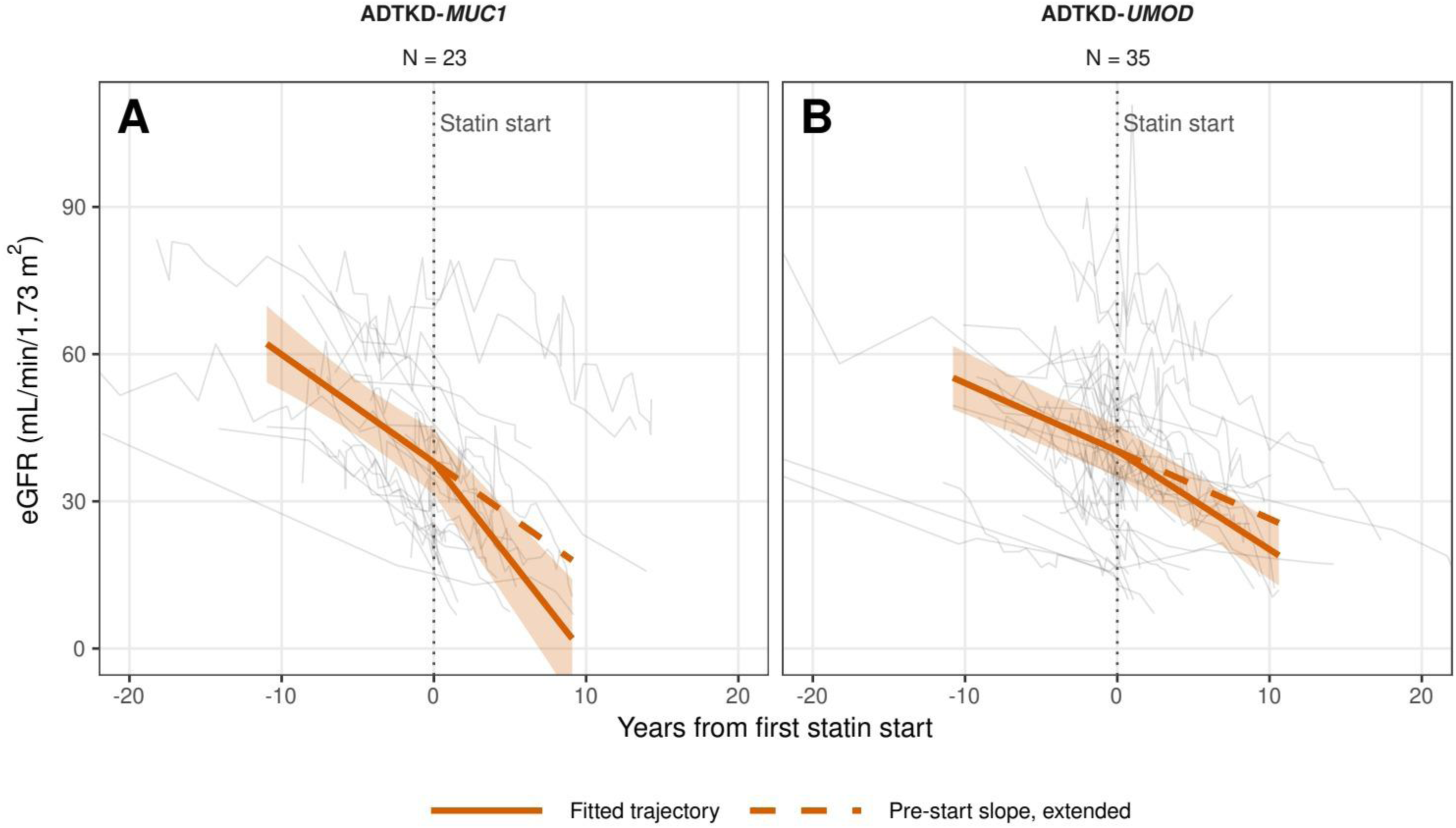
Pre- and post-statin eGFR decline by disease type. Patients with ADTKD-*MUC1* had a more rapid decline in eGFR after statin initiation. The thin grey lines indicate individual patients. The shaded bands represent the 95% confidence interval of the fixed effects from the primary model. Fit is only shown where at least 5 patients contribute to the data.

**Figure 4.**
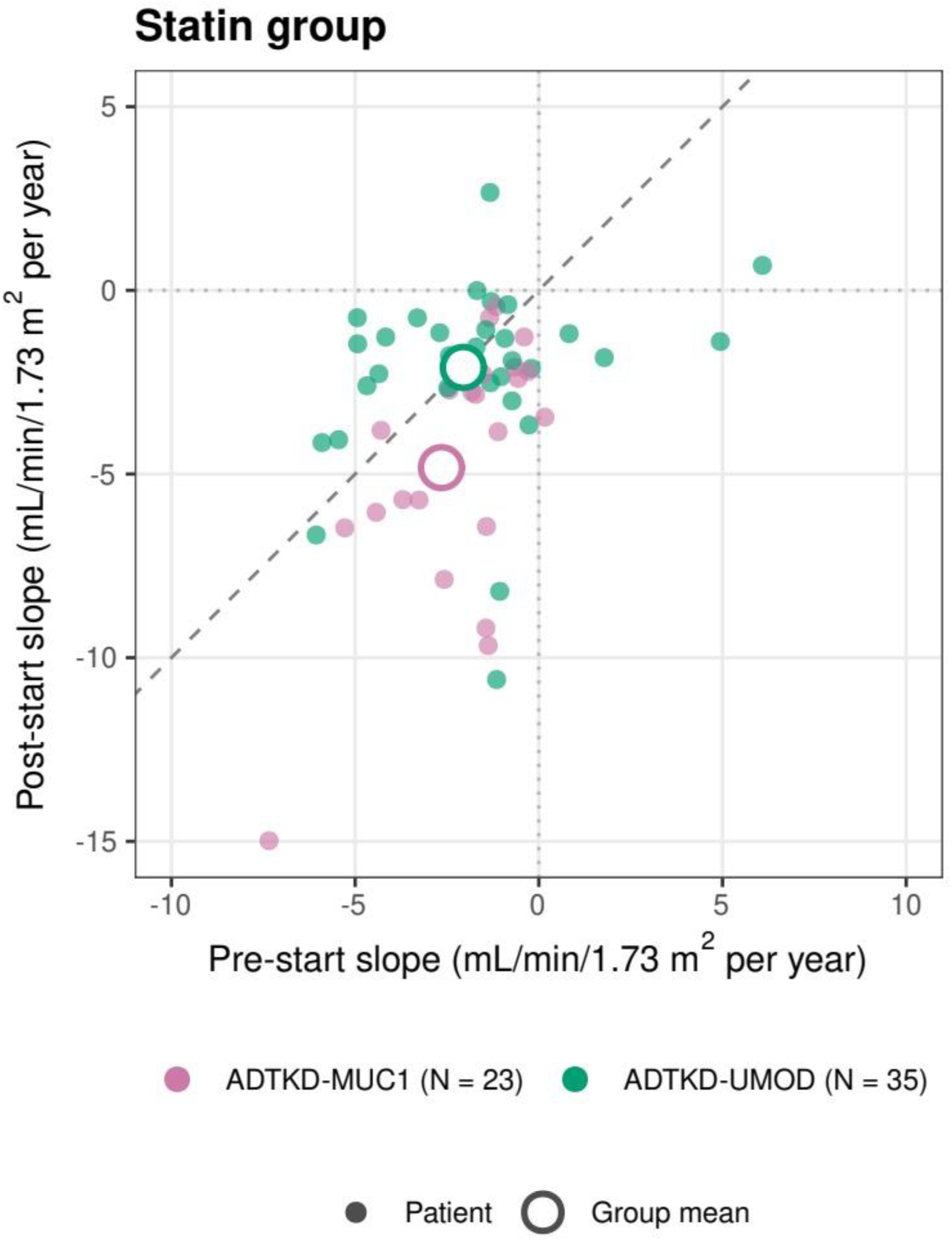
Individual pre- and post-start slopes in the statin group by disease type. The grey dashed line is the unity line and indicates no change in eGFR pre- or post-time zero. 19/23 ADTKD-*MUC1* individuals showed an accelerated decline in eGFR post-statin initiation vs. 18/35 individuals with ADTKD-*UMOD* (p=0.016).

**Figure 5.**
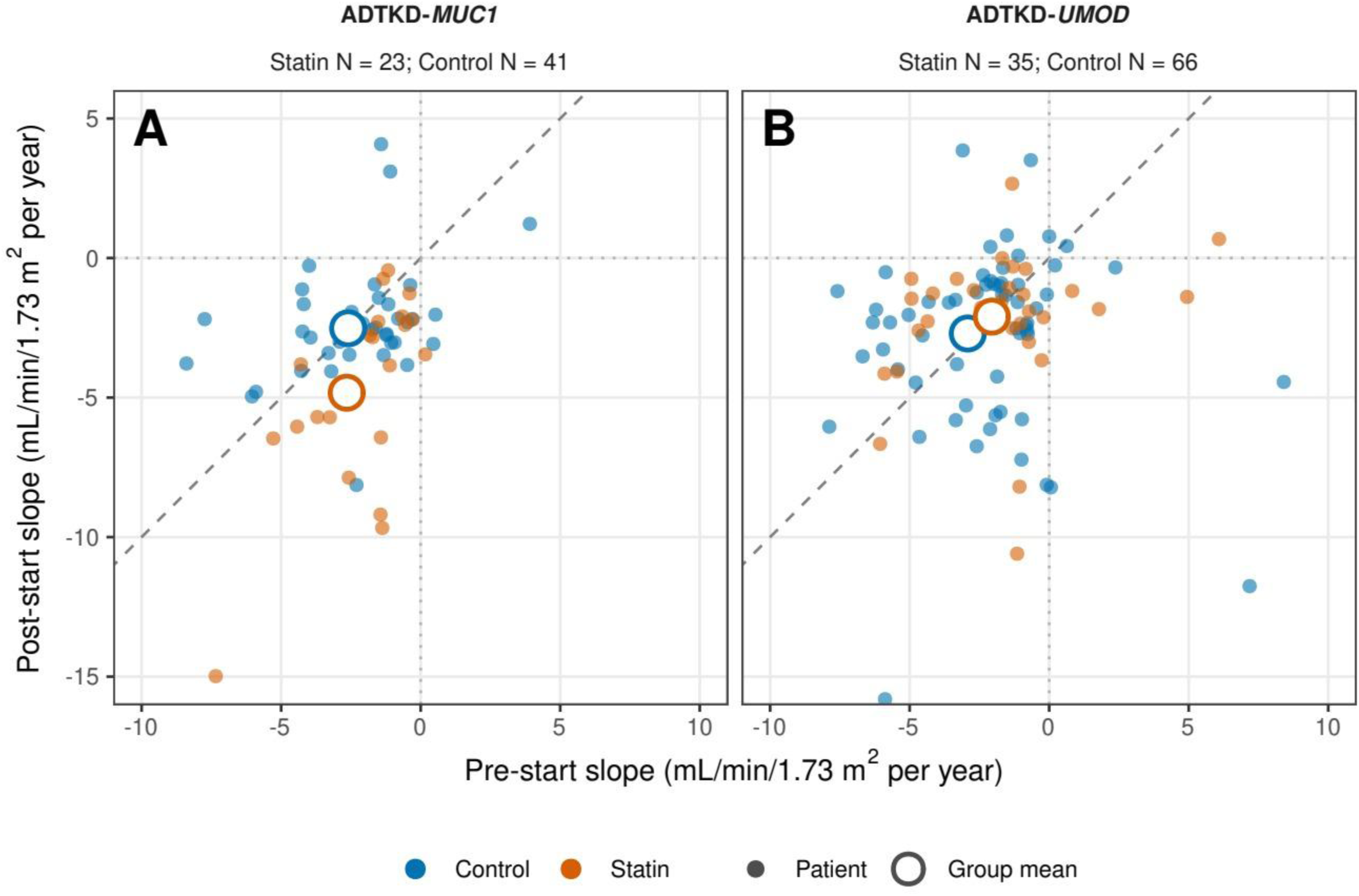
Individual pre- and post-start slopes by statin use in A) ADTKD-*MUC1* patients and B) ADTKD-*UMOD* patients by statin use. The grey dashed line is the unity line and indicates no change in eGFR pre- or post-time zero. 19/23 ADTKD-*MUC1* individuals showed an accelerated decline in eGFR post-statin initiation vs. 24/41 ADKD-MUC1 controls (p=0.049). 18/35 individuals with ADTKD-*UMOD* showed an accelerated decline in eGFR post-statin initiation vs. 30/66 ADKD-UMOD controls (p=0.567).

For ADTKD-*UMOD* patients with pre- and post-statin eGFR values, the mean eGFR decline pre-statin initiation was −1.80 (−2.40, −1.19) ml/min/1.73m^2^/year and post-statin initiation was −2.07 (−2.74, −1.41) ml/min/1.73m^2^/year, with a statistically insignificant difference of −0.28 (−1.03, 0.48) ml/min/1.73m^2^/year (p=0.467). Figure 3 shows eGFR decline pre- and post-statin initiation, demonstrating the non-significant decline in eGFR after statin initiation in ADTKD-*UMOD* patients. Figures 4 and 5 show eGFR decline pre- and post-statin for individual patients. 18/35 (51%) individuals with ADTKD-*UMOD* showed an increase in eGFR decline post-statin, which was similar to 30/66 (45%) ADTKD-*UMOD* controls (p=0.567) (see Figure 5).

In addition to showing that patients without prior statin eGFR data had milder disease, with a higher age-adjusted eGFR at time zero, we wanted to estimate the eGFR decline prior to statin usage. To estimate baseline eGFR decline pre-time zero for our ADTKD patients without pre-statin eGFR values, we developed a multivariate regression equation using data from 467 participants in our registry, with uncertainty quantified by bootstrap intervals. For comparison, we also estimated the pre-start slope for our patients with pre-and post-statin eGFR values (see Table 4). We found that the estimates compared favorably in ADTKD-*UMOD* and ADTKD-*MUC1* patients with known pre-statin eGFR values, with confidence intervals overlapping for the imputed and observed slopes in all cases. For ADTKD-*MUC1* patients with no pre-statin data, we estimated a pre-eGFR slope of −1.89 (−2.41, −1.30) ml/min/1.73m^2^/year. These patients had a post-eGFR slope of −2.44 (−3.26, −1.62) ml/min/1.73m^2^/year.

**Table 4.** Comparison of imputed pre-start slopes observed pre-start slopes and post-start slopes.

| **ADTKD** | **Comparison** | **Imputed pre-start slope** | **Observed pre-start slope** | **Post-start slope** |
|---|---|---|---|---|
| ADTKD-*MUC1* | Statin Group | -2.95 (-3.34, -2.60) | -2.11 (-2.82, -1.40) | -3.90 (-4.81, -3.00) |
|  | No pre-statin data | -1.89 (-2.41, -1.30)<sup>1</sup> | — | -2.44 (-3.26, -1.62) |
| ADTKD-*UMOD* | Statin Group | -1.73 (-2.02, -1.45) | -1.80 (-2.40, -1.19) | -2.07 (-2.74, -1.41) |
|  | No pre-statin data | -1.74 (-2.02, -1.49)<sup>1</sup> | — | -1.26 (-2.14, -0.37) |

Five patients stopped taking their statin and reported eGFR values before and after cessation of the medication. Each of these patients had an increase in their eGFR from their last lab while taking a statin to their most recent lab after stopping (Figure 6 and Table 5), with a mean increase of 4.28 ± 2.34 ml/min/1.73m^2^ over a mean time period of 3.68 ± 2.52 months. Patient B also stopped SGLT2 inhibitor usage at the time of stopping statin usage.

**Figure 6.**
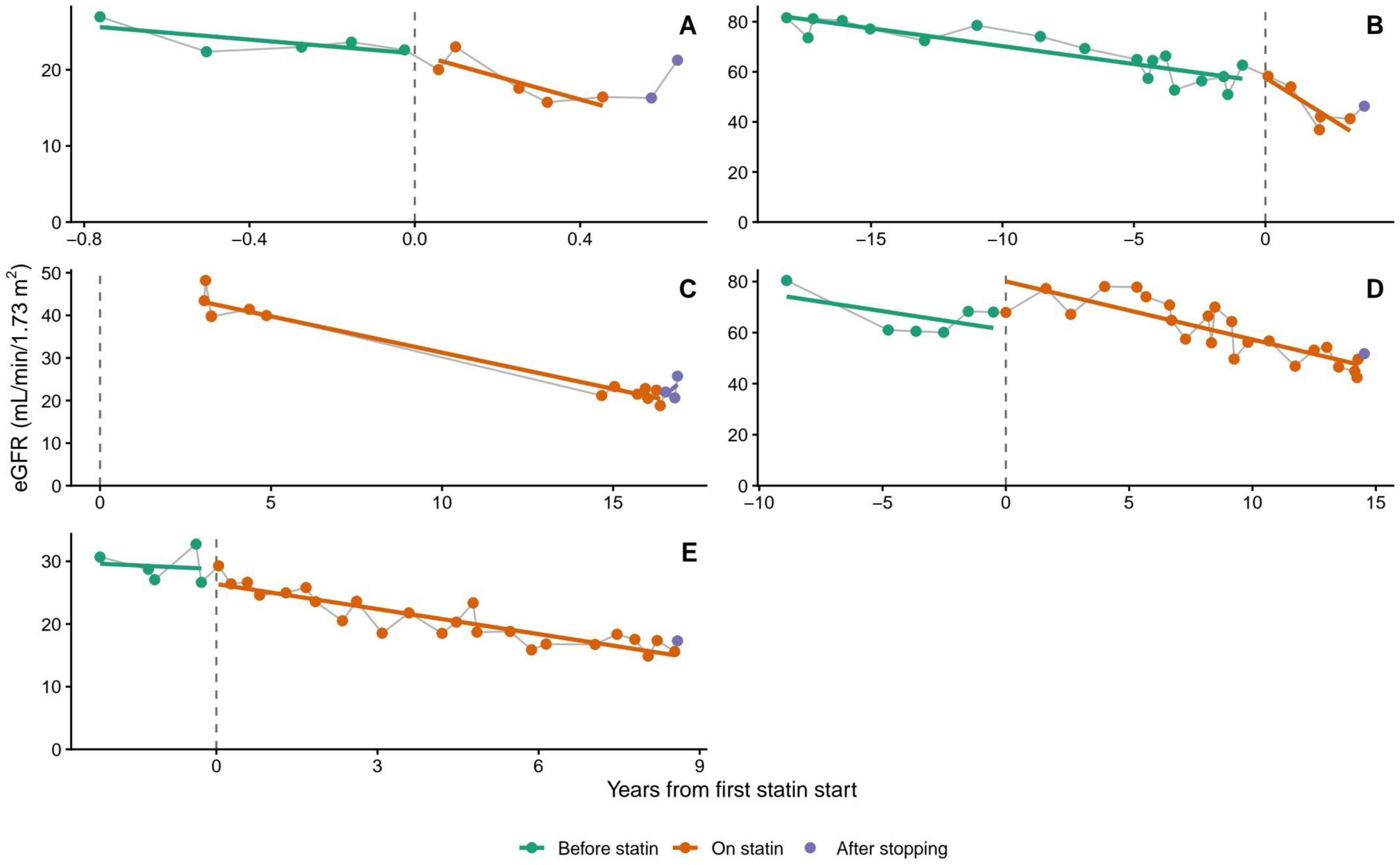
Individual eGFR trajectories for patients with eGFR data before, during, and after statin usage. Patient b was also receiving an SGLT2 inhibitor and stopped it at the same time as stopping the statin.

**Table 5.**
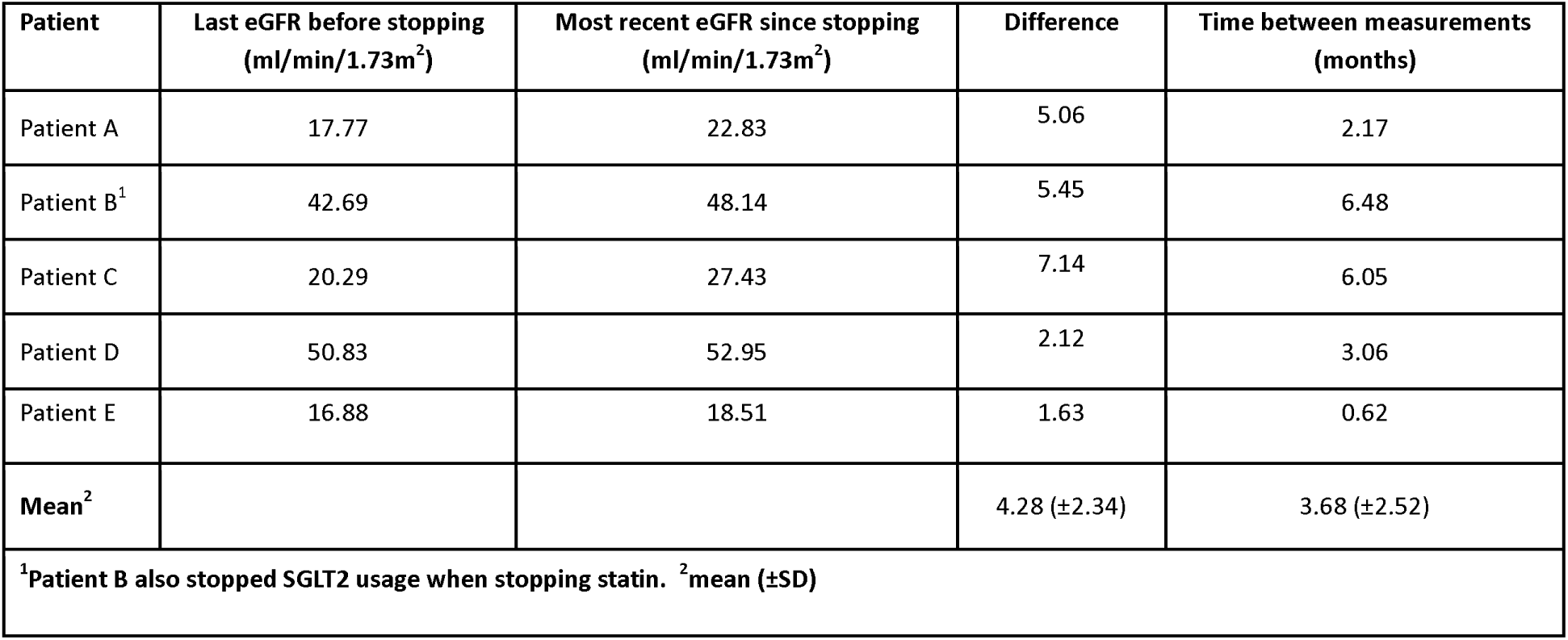
Observed changes in eGFR after stopping statin.

| **Patient** | **Last eGFR before stopping (ml/min/1.73m<sup>2</sup>)** | **Most recent eGFR since stopping (ml/min/1.73m<sup>2</sup>)** | **Difference** | **Time between measurements (months)** |
|---|---|---|---|---|
| Patient A | 17.77 | 22.83 | 5.06 | 2.17 |
| Patient B<sup>1</sup> | 42.69 | 48.14 | 5.45 | 6.48 |
| Patient C | 20.29 | 27.43 | 7.14 | 6.05 |
| Patient D | 50.83 | 52.95 | 2.12 | 3.06 |
| Patient E | 16.88 | 18.51 | 1.63 | 0.62 |
| **Mean<sup>2</sup>** |  |  | 4.28 (±2.34) | 3.68 (±2.52) |

**<sup>1</sup>Patient B also stopped SGLT2 usage when stopping statin. <sup>2</sup>mean (±SD)**

## Discussion

In this investigation, we identified that the initiation of statin medications, most commonly for dyslipidemia, was significantly associated with an accelerated rate of eGFR decline in patients with ADTKD-*MUC1*. There was an increase in eGFR decline from −2.11 (−2.82, −1.40) ml/min/1.73m^2^/year pre-statin to −3.90 (−4.81, −3.00) ml/min/1.73m^2^/year post-statin, with a statistically significant difference of −1.80 (−2.76, −0.84) ml/min/1.73m^2^/year (p<0.001). The results were remarkably consistent, with 19/23 (83%) patients who started statins experiencing a post-statin acceleration in eGFR decline vs. 18/35 (51%) patients with ADTKD-*UMOD*. Patients with ADTKD-*UMOD* who were started on statins did not have a similar statistically significant decline in eGFR after starting statins. We constructed a control group of ADTKD-*MUC1* patients and assigned a time zero to this group that was matched to patient characteristics at statin initiation in ADTKD-*MUC1* patients. This control group did not show a statistically significant worsening of eGFR decline after the time zero start point. Data were obtained from patients in many different collaborators and countries and across statins. In addition, in five patients who stopped statins, the eGFR increased over the following months. The results of our study indicate that statin usage is associated with accelerated eGFR decline in ADTKD-*MUC1* and confirms prior findings.^10^

We also studied patients for whom we did not have eGFR values prior to starting statins. We hypothesized a priori that these patients had a milder eGFR decline prior to statin usage and that statin usage would be associated with a worsening in eGFR decline that was milder compared to patients with pre- and post-statin eGFR data. Consistent with a priori expectations, patients without pre-statin eGFR data, appeared to have milder disease, with a higher initial eGFR after adjustment for age than ADTKD-*MUC1* patients with pre- and post-eGFR data. We estimated eGFR decline in the prior three years to baseline eGFR for these patients and showed that the estimated pre-baseline eGFR decline was lower than the eGFR decline while on statins.

There are notable shortcomings to this investigation. First, due to the rarity of ADTKD, there was a limited number of patients receiving statins in all groups. There was not enough statistical power to determine definitively that there was not a mild acceleration in eGFR decline in ADTKD-*UMOD* patients. Second, the data was collected in a retrospective manner and could suffer from recall bias. Patients and nephrologists might have been more likely to report cases if there was a significant decline in eGFR post-statin usage. Notably, we collected data on ADTKD-*UMOD* patients in a similar manner but did not see a similar acceleration in eGFR decline. Indication bias may have also been present. When referred to nephrologists, patients with ADTKD-*MUC1* may have been started on other medications that influenced eGFR slope. We checked for concomitant medication administration and did not identify any significant interactions. Patients with ADTKD-*UMOD* would have suffered from the same bias. Another possible indication bias was that patients were having worsening atherosclerosis at the start of statin therapy, and this accelerated atherosclerosis caused a worsening eGFR. However, the majority of patients stated that statins were started because of dyslipidemia and not because of vascular events.

Several randomized studies have shown a specific benefit of lipid-lowering medications in reducing cardiovascular events in patients with CKD.^28^ These studies have generally included patients with many types of CKD, including diabetic kidney disease. Patients with ADTKD have tubulointerstitial kidney disease without hyperglycemia, proteinuria, and with minimal hypertension and may be at a decreased risk from atherosclerosis compared to other patients with CKD. Of 221 individuals over age 50 in the Wake Forest-Charles University ADTKD cohort, only 6% of ADTKD-*MUC1* patients and 15% of ADTKD-*UMOD* patients reported a history of vascular events (see Table 6).

**Table 6.**
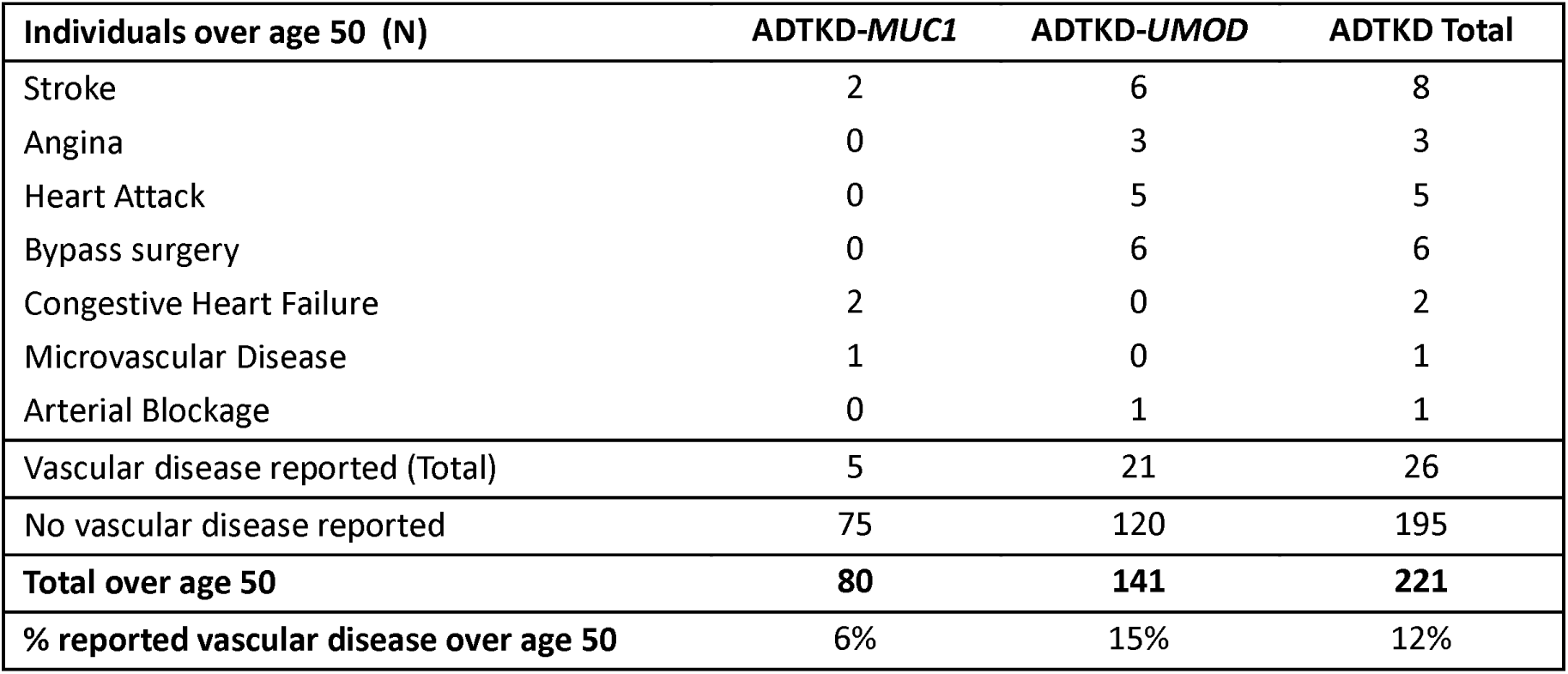
ADTKD individuals over age 50 reporting vascular disease.

While this study was retrospective in nature and could not assign causality, there was consistent evidence in ADTKD-*MUC1* patients of an acceleration of eGFR decline in association with statin initiation. Given these findings, we recommend that patients immediately discuss the risks and benefits of statin usage with their nephrologists and cardiologists. Changes in eGFR pre- and post-statin usage should be examined. Risk profiling with coronary calcium scores or other measures of atherosclerosis and careful review of statin indications should be considered. Physicians will need to balance the known benefits of statins in chronic kidney disease vs. the potential loss of kidney function in ADTKD-*MUC1* patients receiving statins. Patients should also avoid consumption of red yeast rice, which affects the mevalonate pathway in a similar manner to statins.^29^

We did not detect a statistically significant increase in eGFR decline in patients with ADTKD-*UMOD*, though our power was limited. Patients with ADTKD-*UMOD* who have worsening eGFR decline after starting statin therapy may also benefit from further atherosclerotic risk assessment and consideration of alternate therapies.

Bisphosphonates are another class of medications that inhibit the mevalonate pathway, used to treat osteoporosis, osteopenia and other bone-loss diseases. The target for bisphosphonate is further downstream of mevalonate, targeting farnesyl diphosphate synthase (FDPS), the enzyme that converts geranyl pyrophosphate (GPP) into FPP in a mechanism that also leads to reduced prenylation.^30^ We plan to pursue further studies to determine the effects of bisphosphonates on eGFR decline in ADTKD patients.

## Conclusions

In summary, we found that ADTKD-*MUC1* patients who begin statin therapy have an accelerated loss of kidney function compared to pre-statin initiation. Statin initiation did not result in a statistically significant increase in eGFR decline in patients with ADTKD-*UMOD*, though there was limited power to detect a difference. ADTKD-*MUC1* patients with abnormal lipid profiles should discuss their options for lipid-lowering therapy with their physicians and consider the potential detrimental effects statin therapy may have on their kidney function while balancing the cardiovascular benefits that statins have been shown to provide in chronic kidney disease.

## Data Availability

All data produced in the present study are available upon reasonable request to the authors.

## Acknowledgements

AJB was supported by The Black Brogan Foundation, The Carlos Slim Health Foundation, The Rassmuss Foundation, Critical-Path Institute and US Food and Drug Administration Contract 75F40124C00106, CKD Biomarkers Consortium Pilot and Feasibility Studies Program funded by NIH-NIDDK (U01 DK103225), and Soli Deo Gloria. Wake Forest University Health Sciences REDCap is supported by National Center for Advancing Translational Sciences (NCATS) (UM1TR004929). SK was supported by the Ministry of Education, Youth and Sports of the Czech Republic through the following projects: the MULTIOMICS_CZ (Programme Johannes Amos Comenius, Ministry of Education, Youth and Sports of the Czech Republic,//ID Project CZ.02.01.01/00/23_020/0008540) and the National Institute for Treatment of Metabolic and Cardiovascular Diseases (NW26A-CARDIA) – both Co-funded by the European Union; the INTER-EXCELLENCE II grant LUAUS24087; and by the National Center for Medical Genomics (LM2023067), MŽ was supported by grant NW26-07-00090 from the Agency for Health Research of the Czech Republic. The authors thank all participating clinicians, researchers, individuals and their families.

## Notes

### Competing Interest Statement

The authors have declared no competing interest.

### Author Declarations

The study was approved by the Wake Forest University Health Sciences Institutional Review Board (WFUHS IRB00158233). Retrospective Study of Medication Use in Autosomal Dominant Tubulointerstitial Kidney Disease.

