## Supplemental Material for "Statin Usage is Associated with Acceleration in Kidney Function Decline in Autosomal Dominant Tubulointerstitial Kidney Disease-*MUC1*"


#### Table of contents



| | |
|---|---|
| Supplementary Material S1: REDCap data collection form. | Pages 2 - 4 |
| Supplementary Figure S2: Timeline of statin patient follow-up. | Pages 5 - 6 |
| Supplementary Methods. | Pages 7 - 10 |

| Question | Response format |
| --- | --- |
| **Contact and Study ID** | |
| Collaborator name | Free text |
| Collaborator email | Free text |
| Collaborator institution | Free text |
| Collaborator country | Free text |
| Patient identifier | Free text |
| **Demographic Information** | |
| Individual's current genetic diagnosis | Single choice: MKD genotyped; UKD genotyped; REN genotyped |
| Individual's specific mutation | Single choice from a long list of UMOD p. variants, plus Other (list cut for brevity) |
| What other UMOD mutation? | Free text |
| Month of birth | Single choice: 01 to 12 |
| Year of birth | Single choice: 1900 to 2026 |
| Sex | Single choice: Female; Male |
| Race | Single choice: White; Black or African American; Asian or Pacific Islander; American Indian or Alaskan Native; Unknown, not reported; Indian (from India) |
| Has patient reached end stage renal disease (ESRD)? | Single choice: Yes; No |
| What month did the patient reach ESRD? | Single choice: 01 to 12 |
| What year did the patient reach ESRD? | Single choice: 1900 to 2026 (list cut for brevity) |
| **Statin and Cholesterol Lowering Medication History** | |
| Has the patient ever been on a statin? | Single choice: Yes; No |
| Has the patient taken another, non-statin, cholesterol lowering medication? | Single choice: ezetimibe (Zetia); fenofibrate (Antara, Lipofen); gemfibrozil (Lopid); prescription niacin (Niacor); prescription omega-3 fatty acids (Lovaza, Omacor, Vascepa); other cholesterol lowering medication; no such medicine |
| Another, non-statin, cholesterol lowering medication not listed above | Free text |
| Date the patient was prescribed or first known to be taking this non-statin medication | Free text (date: yyyy-mm-dd) |
| Is the patient currently taking this non-statin medication? | Single choice: Yes; No |
| Date the patient stopped taking this non-statin medication | Free text (date: yyyy-mm-dd) |

| | |
| --- | --- |
| Is information available on the patient's lipid panel from before, while taking, and/or after stopping the statin? | Checkboxes: available before statin; available during statin; available after statin; not available |
| **Lipid panel questions repeated for before, during and after statin** | |
| Total cholesterol (mg/dL or µmol/L) | Numeric |
| Total cholesterol units | Single choice: mg/dL; µmol/L |
| Calculated LDL (mg/dL or µmol/L) | Numeric |
| LDL units | Single choice: mg/dL; µmol/L |
| HDL (md/dL or µmol/L) | Numeric |
| HDL units | Single choice: mg/dL; µmol/L |
| Triglycerides | Numeric |
| Triglycerides units | Single choice: mg/dL; µmol/L |
| Was this panel done fasting? | Single choice: Yes; No; I'm not sure |
| Indication, reason for taking a statin | Checkboxes: high cholesterol; heart attack; stroke; other |
| Another reason for taking a statin not listed above | Free text |
| **Statin questions repeated for up to five statins** | |
| Name of the statin | Single choice: atorvastatin (Lipitor); fluvastatin (Lescol XL); lovastatin; pitavastatin (Livalo); pravastatin; rosuvastatin (Crestor); simvastatin (Zocor, Flolipid); atorvastatin/ezetimibe combination; other |
| Another statin not listed above | Free text |
| Dose (mg) | Single choice: 5; 10; 15; 20; 40; 80; other |
| Another dosage not listed above | Free text |
| Date the patient was prescribed or first known to be taking a statin | Free text (date: yyyy-mm-dd) |
| Is the patient currently taking this statin? | Single choice: Yes; No |
| Date the patient stopped taking a statin | Free text (date: yyyy-mm-dd) |
| Did the patient's dosage or statin change? | Single choice: Yes; No |
| **GLP-1 Agonist questions (repeated for up to three GLP-1 agonists)** | |
| Has the patient ever been on a GLP-1 agonist? | Single choice: Yes; No |
| Name of the GLP-1 medication | Single choice: semaglutide (Ozempic, Wegovy, Rybelsus); tirzepatide (Mounjaro, Zepbound); liraglutide (Victoza, Saxenda); dulaglutide (Trulicity); exenatide (Byetta, Bydureon BCise); lixisenatide (Adlyxin); orforglipron (Foundayo); other |

| | |
| --- | --- |
| Another GLP-1 agonist not listed above | Free text |
| Method of administration | Single choice: subcutaneous injection; oral tablet; other; I'm not sure |
| Date the patient was prescribed or first known to be taking a GLP-1 agonist | Free text (date: yyyy-mm-dd) |
| Is the patient currently taking this GLP-1 medication? | Single choice: Yes; No |
| Date the patient stopped taking the GLP-1 agonist | Free text (date: yyyy-mm-dd) |
| Did the patient have another GLP-1 agonist they were taking? | Single choice: Yes; No |
| **SGLT-2 Inhibitor Questions (repeated for up to three SGLT-2 inhibitors)** | |
| Has the patient ever taken an SGLT-2 inhibitor? | Single choice: Yes; No |
| Name of the SGLT-2 medication (Medications 1 and 2) | Single choice: empagliflozin (Jardiance); dapagliflozin (Farxiga); canagliflozin (Invokana); bexagliflozin (Brenzavvy); ertugliflozin (Steglatro); sotagliflozin (Inpefa); other |
| Another SGLT-2 inhibitor not listed above | Free text |
| Date the patient was prescribed or first known to be taking an SGLT-2 inhibitor | Free text (date: yyyy-mm-dd) |
| Is the patient currently taking this SGLT-2 medication? | Single choice: Yes; No |
| Date the patient stopped taking the SGLT-2 medication | Free text (date: yyyy-mm-dd) |
| Did the patient have another SGLT-2 inhibitor they were taking? | Single choice: Yes; No |
| **Serum Creatinine Labs (Repeated for Labs 1-30)** | |
| Lab date | Free text (date: yyyy-mm-dd) |
| Serum creatinine value | Numeric |
| Serum creatinine units | Single choice: mg/dL; umol/L |
| Serum creatinine (mg/dL) | Calculated from value and units |
| Add another lab | Single choice: Yes; No |

**Supplementary Material S1: REDCap data collection form.** Investigators entered data into a standardized REDCap form attached here. The form collected data on demographics ADTKD disease type, serum creatinine values with their corresponding dates, statin type other lipid lowering medications, lipid profile, and SGLT2 inhibitor and GLP1 agonist use.

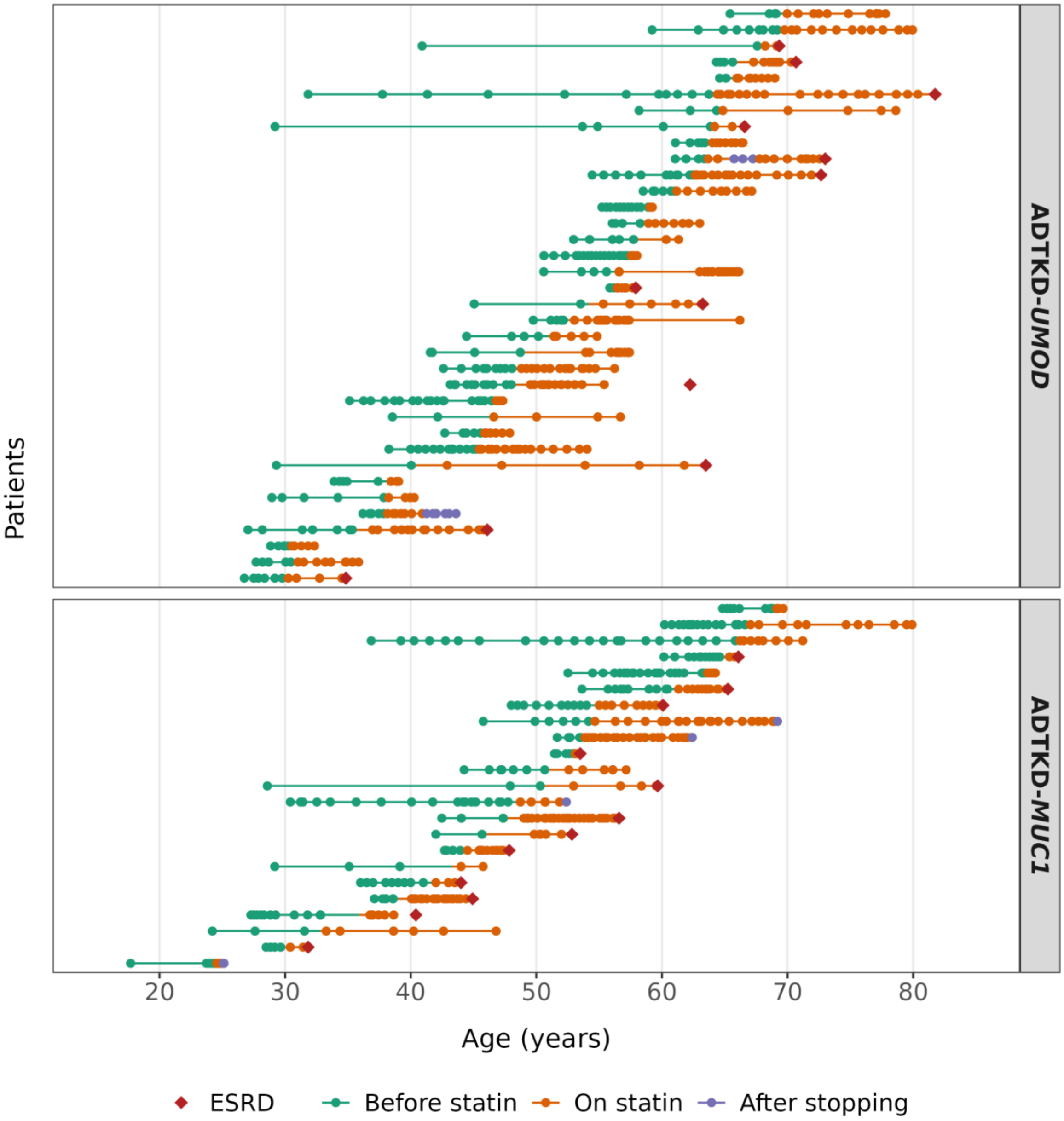

Patients
ADTKD-*UMOD*
ADTKD-*MUC1*
20 30 40 50 60 70 80
Age (years)
ESRD
Before statin
On statin
After stopping

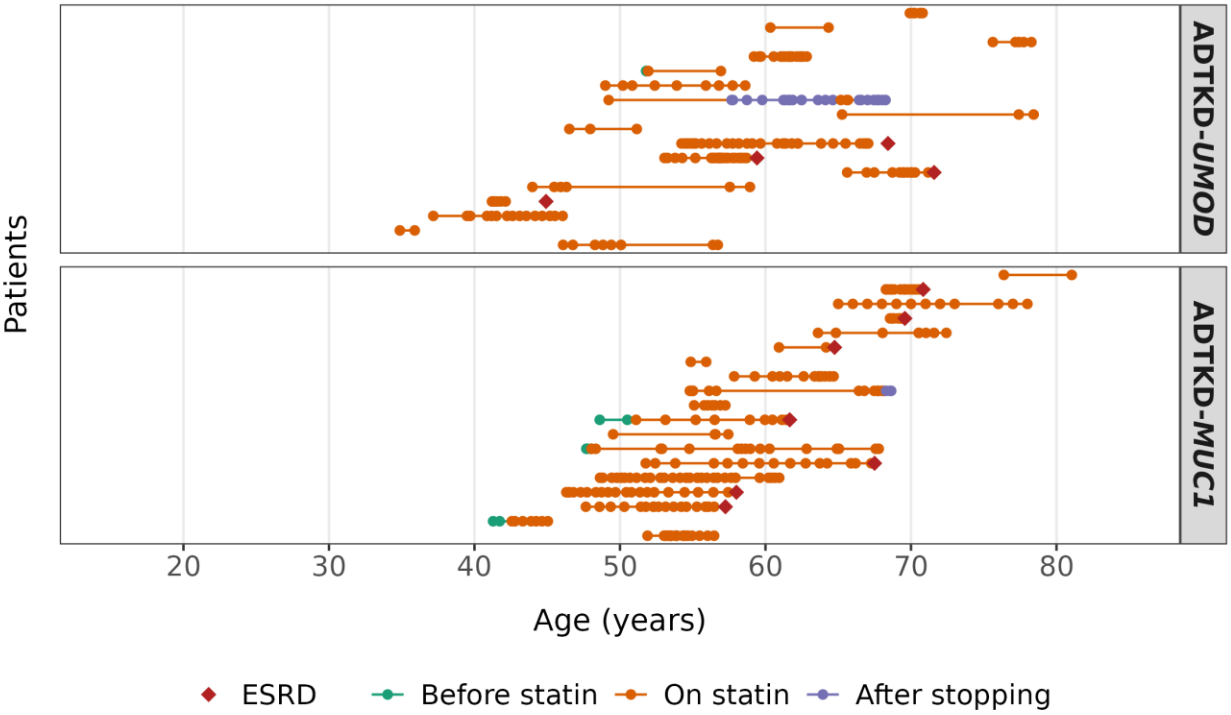


**Supplementary Figure S2: Timeline of statin patient follow-up.** Each point represents a serum creatinine laboratory measurement. The points are color coded according to if they occurred pre-statin initiation, while taking a statin, or after stopping a statin (before statin, on statin, and after stopping in the legend). The ages at which patients reached kidney failure are indicated on each patient’s individual timeline.

### Supplementary Methods

**Definition of statin intensity.** The dosages for each statin medication which define whether a patient’s prescribed medication was low, moderate or high intensity.

| Statin | High Intensity (≥50%) | Moderate Intensity (30-49%) | Low Intensity (<30%) |
| --- | --- | --- | --- |
| Atorvastatin | 40mg (80mg) | 10mg (20mg) | — |
| Lovastatin | — | 40mg (80mg) | 10mg (20mg) |
| Pravastatin | — | 40mg (80mg) | 10mg (20mg) |
| Rosuvastatin | 20mg (40mg) | 5mg (10mg) | — |
| Simvastatin | — | 20mg (40mg) | 10mg |

#### Primary linear mixed-effects model.

For patient $i$, at visit $j$ with $t$ being the time in years from time zero:

$$
\begin{aligned}
Y_{i,j} = {} & (\alpha_0 + \alpha_1 \times D_i + \alpha_2 \times S_i + \alpha_3 \times D_i \times S_i) \\
& + (\gamma_0 + \gamma_1 \times D_i + \gamma_2 \times S_i + \gamma_3 \times D_i \times S_i) \times t_{ij} \\
& + (\beta_0 + \beta_1 \times D_i + \beta_2 \times S_i + \beta_3 \times D_i \times S_i) \times \left(t_{ij}\right)^+ \\
& + (\delta_0 + \delta_1 \times D_i + \delta_2 \times S_i + \delta_3 \times D_i \times S_i) \times I\left(t_{ij} \geq 0\right) \\
& + b_{0i} + b_{1i} \times t_{ij} + b_{2i} \times \left(t_{ij}\right)^+ + \epsilon_{ij}
\end{aligned}
$$

where $D = 1$ represents having ADTKD-*MUC1* and $S = 1$ represents being in the statin group. The time after statin initiation in years is represented by $\left(t_{ij}\right)^+ = \max\left(t_{ij}, 0\right)$, and $I\left(t_{ij} \geq 0\right)$ is an indicator function which takes the value of 1 when a laboratory measurement takes place at or after time zero. The $\gamma$ coefficients are related to the pre-time zero slope, the $\beta$ coefficients are related to the change from the pre-time zero slope observed in the post-time zero slope, and the $\delta$ coefficients allow a level shift at time zero so the trajectory is not forced to be continuous at time zero. The random effects $(b_0, b_1, b_2)$ follow a multivariate normal distribution with mean 0 and unstructured covariance; $\epsilon$ follows a normal distribution with mean zero and constant variance.

The table below shows how each of the slope estimates presented in the manuscript are calculated. These estimates are presented alongside unadjusted, two-sided 95% confidence intervals. In text references to these slopes contain p-values which are also unadjusted.

| **ADTKD** | **Comparison** | **Pre-start slope** | **Post-start slope** | **Change in slope** |
|---|---|---|---|---|
| ADTKD-*MUC1* | Control | $\gamma_0 + \gamma_1$ | $\gamma_0 + \gamma_1 + \beta_0 + \beta_1$ | $\beta_0 + \beta_1$ |
| | Statin Group | $\gamma_0 + \gamma_1 + \gamma_2 + \gamma_3$ | $\gamma_0 + \gamma_1 + \gamma_2 + \gamma_3 + \beta_0 + \beta_1 + \beta_2 + \beta_3$ | $\beta_0 + \beta_1 + \beta_2 + \beta_3$ |
| | Difference: Statin - Control | $\gamma_2 + \gamma_3$ | $\gamma_2 + \gamma_3 + \beta_2 + \beta_3$ | $\beta_2 + \beta_3$ |
| ADTKD-*UMOD* | Control | $\gamma_0$ | $\gamma_0 + \beta_0$ | $\beta_0$ |
| | Statin Group | $\gamma_0 + \gamma_2$ | $\gamma_0 + \gamma_2 + \beta_0 + \beta_2$ | $\beta_0 + \beta_2$ |
| | Difference: Statin - Control | $\gamma_2$ | $\gamma_2 + \beta_2$ | $\beta_2$ |
| Difference in ADTKD-*MUC1* and ADTKD-*UMOD* | Difference: Statin - Control | — | $\gamma_3 + \beta_3$ | — |

The model was fit using the following code in R version 4.3.3.

```
lmerTest::lmer(
        eGFR ~ adtkd * statin_cohort * ( years_from_start + years_taking + statin_tv ) +
               ( 1 + years_from_start + years_taking | record_id ),
        data = AnalysisData
)
```

where $D = \text{adtkd}$, $S = \text{statin\_cohort}$, $t_{ij} = \text{years\_from\_start}$, $(t_{ij})^+ = \text{years\_taking}$, and $I(t_{ij} \geq 0) = \text{statin\_tv}$. The data frame, AnalysisData, contained the statin patients with eGFR measurements pre- and post-statin initiation and their matched controls. The data were structured with one row per eGFR measurement and laboratory values after statin cessation were not included. Diagnostics of this model are presented in the diagnostics plot for the primary model figure below.

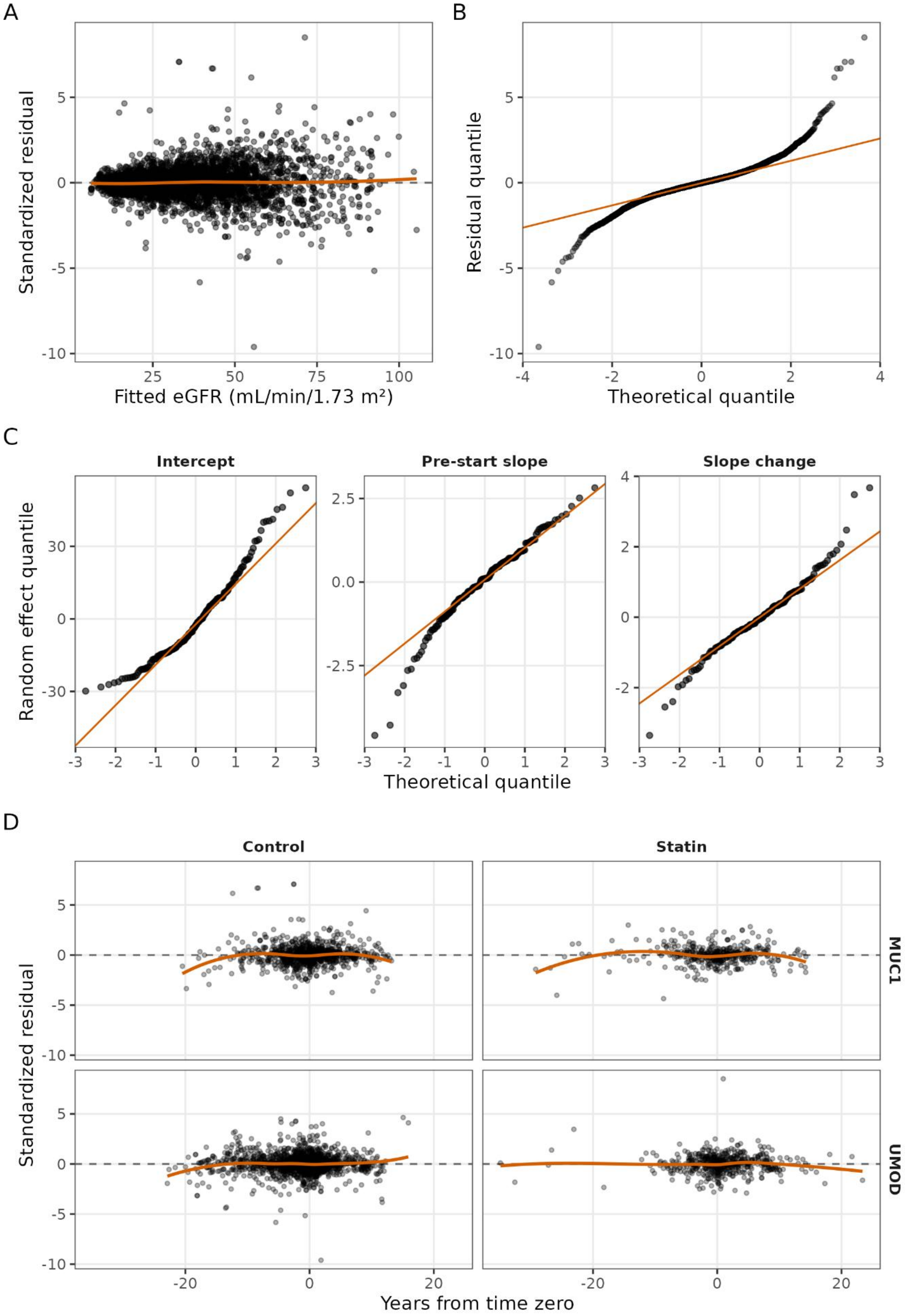

A
Standardized residual
5
0
-5
-10
25
50
75
100
Fitted eGFR (mL/min/1.73 m²)
B
Residual quantile
5
0
-5
-10
-4
-2
0
2
4
Theoretical quantile
C
Random effect quantile
Intercept
30
0
-30
-3
-2
-1
0
1
2
3
Pre-start slope
2.5
0.0
-2.5
-3
-2
-1
0
1
2
3
Slope change
4
2
0
-2
-3
-2
-1
0
1
2
3
Theoretical quantile
D
Standardized residual
Control
Statin
MUC1
5
0
-5
-10
UMOD
5
0
-5
-10
-20
0
20
-20
0
20
Years from time zero

**Diagnostics plot for the primary model. (A)** Conditional residuals against fitted values. **(B)** Normal quantile plot of standardized residuals. **(C)** Normal quantile plots of the patient-level random intercepts, pre-start slopes, and post-start slope changes. **(D)** Residuals by time from time zero.
